# Intracochlear Ossification and Fibrosis as Predictors of Electrode Impedance in Cochlear Implant Users

**DOI:** 10.64898/2026.12.08.26369880

**Authors:** Nicole E. Tomassi, Abbie Hall, Haobing Wang, Caylin R. McCallick, Alexander Geerardyn, Julie G. Arenberg, Alicia M. Quesnel

## Abstract

**Objective:** Foreign body responses are a common result of cochlear implantation and have been thought to affect the resistivity of electrodes, measured clinically as the level of impedance. However, it is not possible to visualize and measure these tissue changes in living human cochlear implant users, posing a limitation in understanding how they affect measured impedance. Post-mortem human temporal bone specimens offer a modality for studying these foreign body responses, but to date, these responses have not precisely been assessed to understand how they affect donor impedance measured during life. The current study aims to address these limitations by using high resolution, 3-dimensional mapping and quantification of intracochlear fibrosis and ossification around individual electrode contacts and comparing them to the last measured impedance.

**Methods:** Human temporal bone specimens were included in the study if the donor was a CI user, did not have a history of meningitis, and the impedance data measured during life was available. The specimens that fit this inclusion criteria were used to generate 3-dimensional reconstructions of the cochleae. The individual electrode locations were mapped and the volume of intracochlear fibrosis and ossification around each contact was quantified. The last measured impedance before death was extracted from the clinical records of each temporal bone donor. The volume of ossification and fibrosis was compared to impedance levels using mixed effect modeling.

**Results:** Histological assessment and impedance were collected for 13 ears. The volume of fibrosis and ossification was typically greatest at the base of the cochlea. There was a significant positive correlation between impedance and fibrosis (p <0.001) as well as ossification (p <0.001). An interaction effect was also significant (p = 0.006) such that the effect of fibrosis on impedance depended on the level of ossification present, and vice versa. There was also a significant effect of age at implantation (p = 0.007), such that older age at implantation was associated with higher impedance.

**Conclusion:** This study used an approach that bridges otopathology with clinical measures from life in humans cochlear implant users and found that fibrosis and ossification related to impedance at the individual electrode level.

## Background

Cochlear implants (CIs) are the most common neural prosthetic and are highly successful in restoring some hearing. Despite efforts over the years to reduce insertion trauma, such as changing surgical techniques and modifying array design, cochlear implantation almost always results in a foreign body response (1–5). Post-mortem human temporal bone specimens from CI donors have been the primary modality for assessing foreign body responses (i.e., fibrosis and ossification) as there is no way to visualize and quantify these responses during life. To investigate how fibrosis and ossification may have impacted the donor during life, some studies have attempted to compare these response to clinical performance data. For example, ossification has been found to affect word recognition scores (6) and fibrosis may be associated with the loss of residual acoustic hearing after implantation (7). These studies have provided empirical evidence of the importance of minimizing these responses but do not provide a potential correlate that could be used during life.

Historically, clinically obtained impedance values have been thought to reflect the environment surrounding the electrode as they measure the resistivity of current flow from an active to a return electrode. Dense, fibrous tissue and ossification act as insulators around the electrodes thereby increasing the resistance of current flow, as illustrated in Figure 1. However, due to the inability to directly assess these foreign body responses during life, research on the relationship between impedance and fibrosis/ossification has been limited to animal studies and tissue-engineered models (8–13). We now have the technology for high resolution 3-dimensional mapping and quantification of intracochlear fibrosis and ossification (14) at individual electrode contacts using post-mortem human temporal bone specimens. This has allowed for a more precise comparison of fibrosis and ossification to clinical impedance measures to potentially determine compromised electrodes in human cochlear implant recipients in the current study.

**Figure 1:**
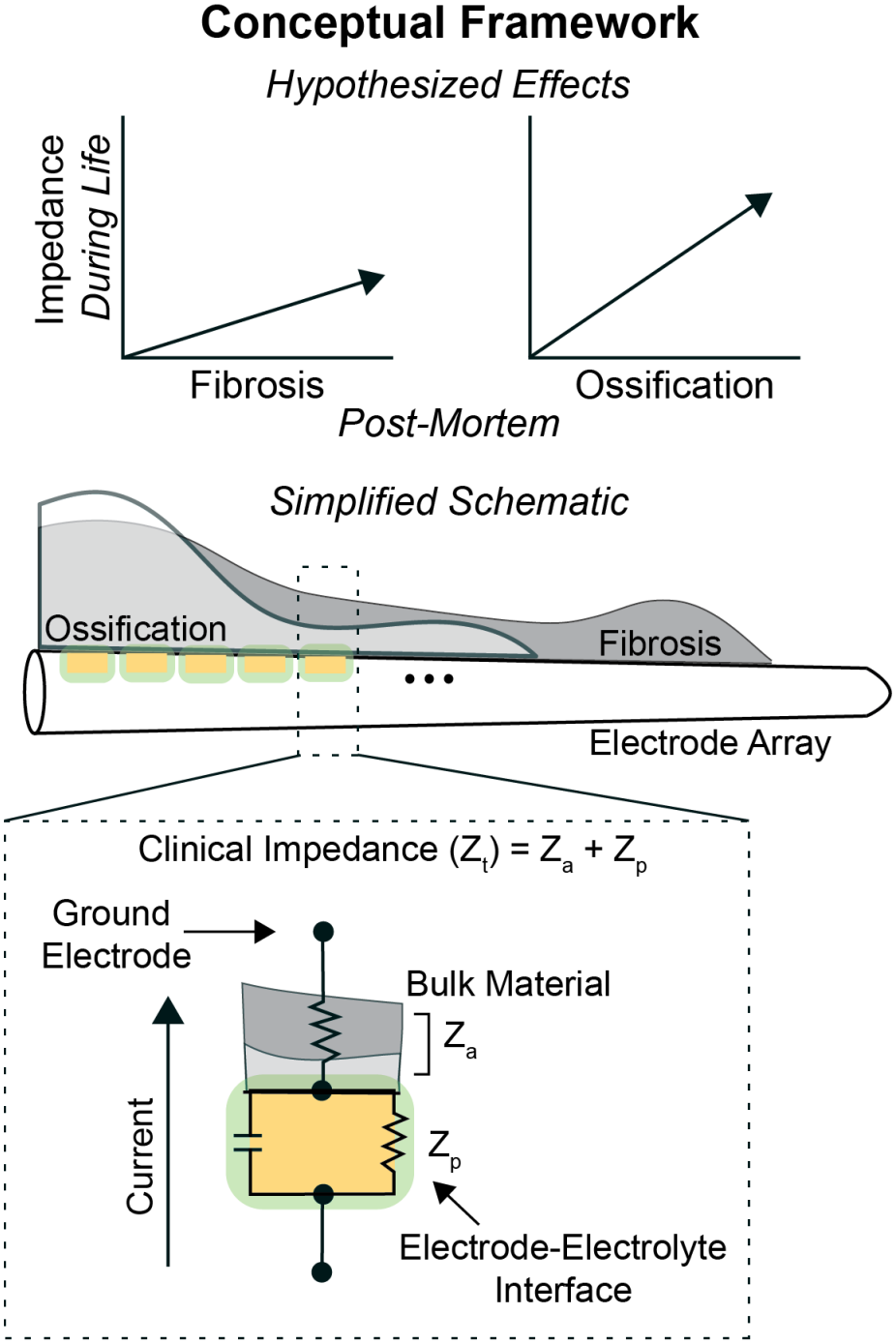
Conceptual framework describing hypothesized impedance trends with various volumes of fibrosis and ossification growth. A simplified schematic is shown to describe hypothesized distribution of fibrosis and ossification. A schematic representation of the various components that make up clinical impedance (i.e., access impedance, Z_a_, and polarization, Z_p_, impedance) is also shown.

From an audiological perspective, monitoring impedance ensures efficient and safe device use. High impedance requires greater voltage to reach the auditory nerve, thus putting the device at risk for exceeding maximum compliance (i.e., the ability to deliver the intended pulse) and reducing battery life (12,15,16). Moreover, increased impedance has been found to relate to decreased acoustic hearing in patients who initially exhibited preserved acoustic hearing post-implantation (17,18) and has been studied as a biomarker for illness and inflammation (15,19,20). Variability in impedance has also been found to negatively impact word recognition scores (21). Understanding the pathophysiological factors (i.e., fibrosis and ossification) that may be contributing to heightened impedance values could therefore be valuable in tailoring CI programming, such as determining whether to deactivate an electrode.

From a surgical perspective, understanding the risks of these foreign body responses for device functionality and overall CI performance could motivate focus on further improving insertion techniques or interventions to reduce these responses. For example, steroid applications have emerged over the past decade (see review: 22) and have provided promise for mitigating fibrosis and ossification responses to implantation. Other techniques, such as slow (23) and robotic (24) insertions, have also been studied to reduce insertion trauma.

The purpose of the current study was to quantify and relate the foreign body response (specifically ossification and fibrosis) to cochlear implantation with clinical impedance. This study will provide a more granular approach for understanding how fibrosis and ossification at the individual contact level may have affected the impedance of those electrodes during the CI donor’s life. A conceptual framework of this study is described in Figure 1. Based on animal models and a theoretical framework, we hypothesized that a direct relationship would be observed such that larger volumes of ossification and fibrosis would be associated with higher impedance. We also expected to observe more ossification and fibrosis growth (and thus higher impedances) at electrodes near the base of the implant, relative to the apex, due to insertion trauma.

## Methods

### Specimen

The temporal bones used in this study are from the Massachusetts Eye and Ear (MEE) collection (IRB. 2021P001593). All temporal bones from donors who were CI users were reviewed. Only donors who had available impedance measurements collected during life were included. Cases with a history of meningitis or that were damaged during processing were excluded from further analysis.

### Histological Processing

Using a standardized protocol, specimens underwent formalin fixation, decalcification, celloidin embedment, and sectioning at a thickness of 20 µm (25). Every tenth section was stained using hematoxylin and eosin (H&E) and digitized using an Aperio AT2 scanner (Leica Biosystems), creating about 30-40 slides through the cochlea per case for analysis.

### 3D Volume Renderings and Virtual Re-sectioning

Digital 3D reconstructions were generated for all specimens following a previously described procedure (14). In brief, histological slices were digitized, cropped, and aligned using custom MATLAB and Amira software. Anatomical regions of the cochlea including the scala tympani, scala vestibuli, and scala media (when visually intact) along with the electrode array tract, fibrosis, and ossification were manually segmented on all digitized slices. These segmentations were then visualized in 3D and resectioned every 200 µm perpendicular to the cochlea spiral using a custom Amira script. The cochlear spiral was generated using Amira’s B-spline function and selecting the organ of Corti in each digitized slice for its points. If the organ of Corti was not visible, an estimation of its position was used based on its position in adjacent slides. The resectioning tool allowed for the adjustment of height and width to ensure all areas of the cochlea ducts were visible and contained in each new slice.

### Quantification of Fibrosis and Ossification

To quantify the volume of fibrosis and ossification around the electrode array, the volume of tissue growth within each resectioned slice that contained part of the electrode array was extracted. Volume of fibrosis and ossification was not restricted to the scala of insertion, to account for translocations, and instead was gathered from all scalae (i.e., media, tympani, and vestibuli). These volumes were calculated by multiplying the voxel size with the voxel counts of the segmentations. The voxel size in the x-y plane was defined by the Aperio AT2 scanner, whereas the voxel size of the z-direction was defined by multiplying section thickness (i.e., 20 µm) by section sampling (i.e., every 10^th^ slice), resulting in a voxel size of 200 µm.

### Determination of Electrode Contact Location

We used the manufacturer description for each array type to determine the length of the active array, the surface area of the electrodes, and the electrode contact spacing along the array. We applied these specifications to the 3D reconstruction of the histologically marked electrode tract to estimate the location of the individual electrode contacts (Figure 2). Using these specifications, we determined that three resectioned 200 µm slices perpendicular to the cochlear spiral were sufficient to sample each electrode contact. We then averaged the growth of fibrosis and ossification across the specified contact locations to gather a precise estimate to compare to the respective impedance values.

**Figure 2:**
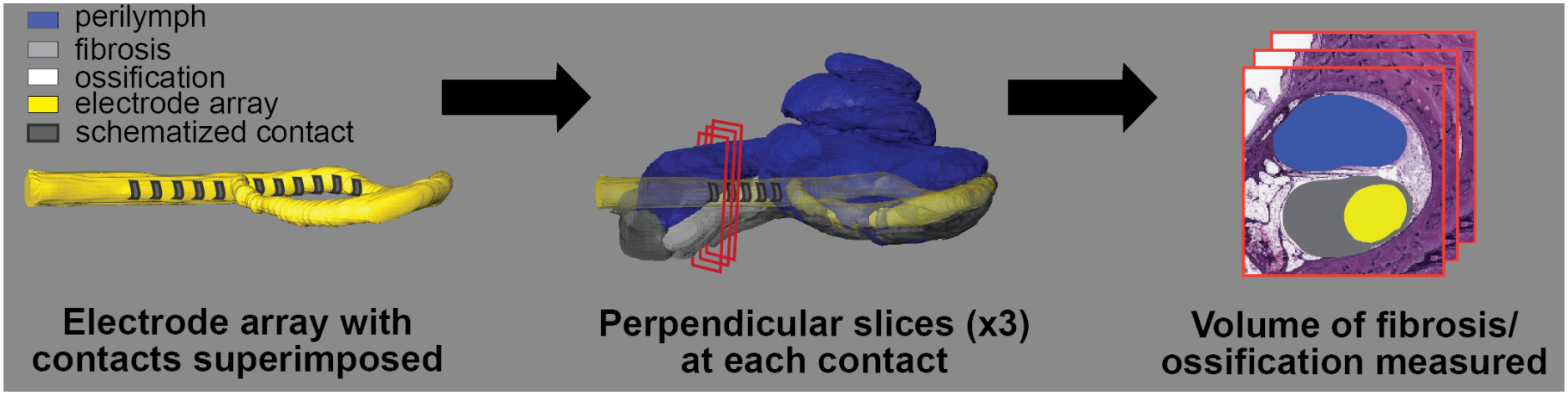
Pipeline of analyses of fibrosis and ossification at each electrode contact. Electrode contacts were determined using manufacturer description of array length and electrode spacing. Virtual resectioning perpendicular to the cochlea spiral was conducted and three slices 200 µm at each contact location were used to extract the volume of fibrosis and ossification surrounding the electrode.

### Clinical Impedance

As illustrated in Figure 1, the electrode impedance is typically made up of two vector components that are measured and summed to result in total electrical impedance (Zt): access resistance (Ra) and polarization impedance (ZP) (16,26,27). While both Advanced Bionics (AB) and Cochlear Americas programming software allow for automatic and manual impedance measurements, the companies have different methods of measurement and recording configurations, Figure 3. Advanced Bionics software provides a direct measure of access resistance as the clinical impedance measure, whereas Cochlear Americas software provides a measure of total impedance (encompassing both access and polarization components). Thus, to account for the impedance reflecting different aspects of resistivity (i.e., access resistance in donors with Advanced Bionics and total impedance in Cochlear Americas), manufacturer was used as a covariate in the statistical modeling.

**Figure 3:**
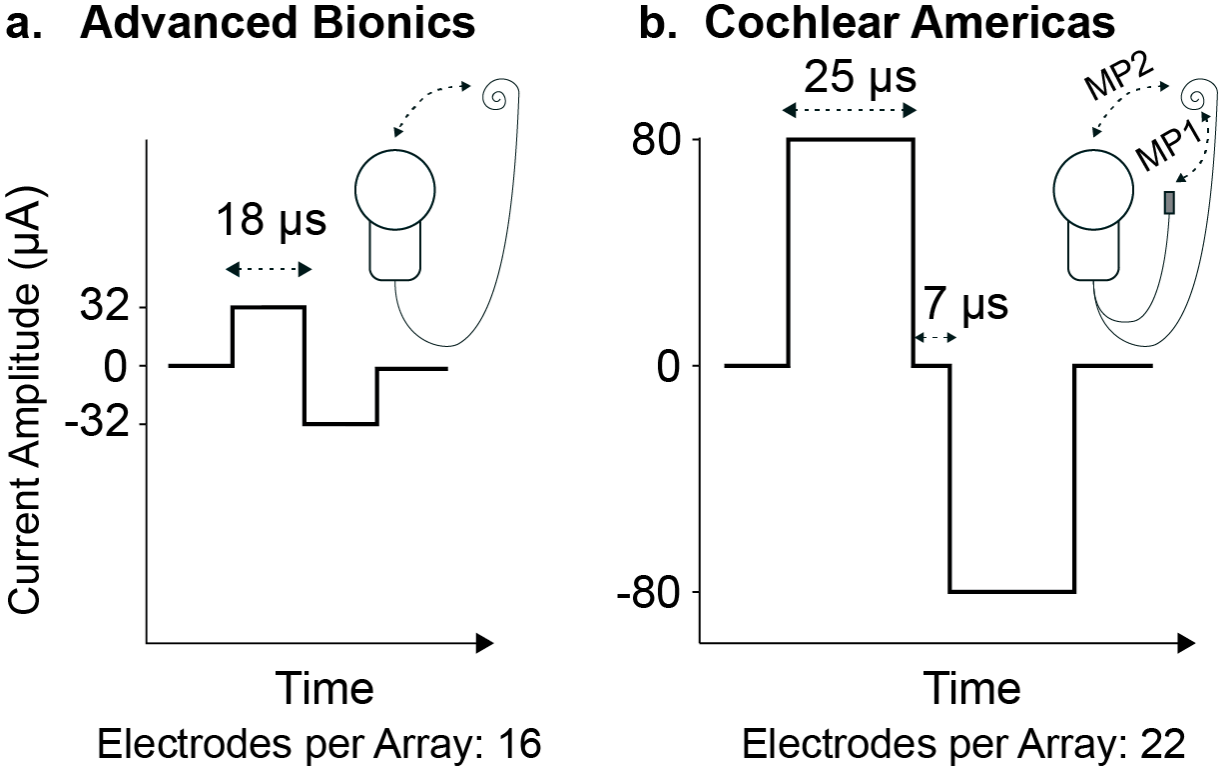
Differences in stimulus and recording configurations between the two manufacturers used in the study. **a.)** Advanced Bionics records impedance in monopolar (MP) configuration, whereas **b.)** Cochlear Americas configuration uses either an extracochlear lead (MP1) or the case electrode (MP2) as the ground electrode. The current study used a configuration that combines these two modes (i.e., MP1+2).

### Statistics

All statistical tests were performed with R software (version 4.5.2). Descriptive statistics were performed on all factors of interest (i.e., fibrosis, ossification, impedance levels). Shapiro-Wilk normality tests were used to assess the distribution of impedances, separated by manufacturer. Initial normality tests yielded significant results (i.e., p < .001 for the distribution of Advanced Bionics and Cochlear Americas impedances), indicating non-normal distributions. Thus, the impedance data was log-transformed to create a more normal distribution for parametric testing. To assess the effects of fibrosis and ossification on clinical impedance, a linear mixed effect model (via the lme4 package) was used. Fibrosis, ossification, and their interaction were factors in the model and donor ears were used as random effects. Manufacturer, age at implantation, and duration of implantation were also included as covariates in the model. An alpha value of 0.05 was set a priori. The model was assessed for multicollinearity using variance inflation factors (VIF) and all predictors had VIF values below 5, indicating acceptable levels of collinearity (28).

## Results

### Clinical Impedance Results

Clinical impedance values averaged across ears throughout the array are described in Figure 4. The average impedance for Advanced Bionics users was 6.56 kΩ (SD = 2.89 kΩ) and ranged from 1.90 kΩ to 15.10 kΩ. The average impedance for Cochlear Americas users was 7.65 kΩ (SD = 3.12 kΩ) and ranged from 2.39 kΩ to 14.0 kΩ. Individual impedance data is shown in the volume figures for each ear in Figure 4 to illustrate patterns between impedance and volume of fibrosis/ossification across the array. The average interval between death and the last measured impedance was 2.5 years (ranging between 0.34-8.88 years).

**Figure 4:**
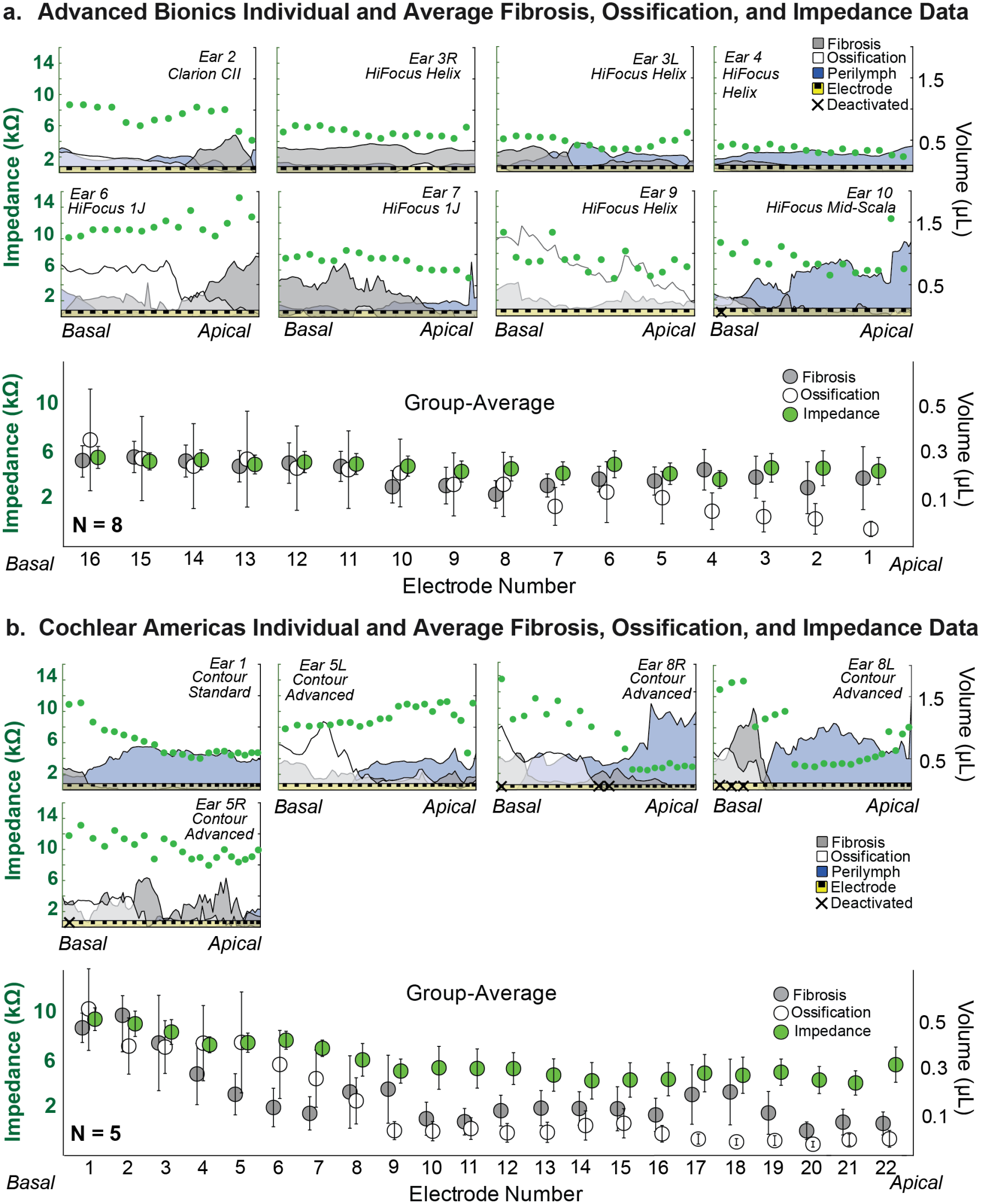
Individual volumes of fibrosis, ossification, and perilymph plotted along the array for each ear is shown and separated by manufacturer (a vs b). Implant array is listed under each ear. Deactivated electrodes are marked by a black x. Group-average fibrosis, ossification, and impedance across the CI is displayed below the individual data. Error bars represent standard deviation.

### Description of Fibrosis and Ossification Growth

Every specimen in the sample had at least one of the foreign body responses (fibrosis or ossification) present. Across specimens, we observed on average 0.21 µL (SD = 0.22 µL) of fibrosis, and 0.17 µL (SD = 0.27 µL) of ossification. Ossification tended to form near the base of the cochlea, likely due to insertion trauma, whereas fibrosis was distributed throughout the cochlea (Figure 4). Individual donor volumes and impedance data across the array are visualized in Figure 4.

### Effect of Fibrosis and Ossification on Impedance Levels

Results of the linear mixed effect model can be found in Table 2. Specifically, we found a significant effect of fibrosis (log-transformed β = 0.89, back-transformed β = 2.44, p < .001), such that greater fibrosis was associated with higher impedance. Similarly, we found a significant effect of ossification (log-transformed β = 0.93, back-transformed β = 2.53, p < .001) such that greater ossification was associated with higher impedance. The relationship between fibrosis and ossification to impedance is visualized in Figure 5a using the raw values and best fit lines for individual ears. The Pearson’s r value corresponding to the individual relationships in Figure 5a is plotted in figure 5b. A majority of the ears had a positive Pearson’s r value, indicating a positive relationship between fibrosis/ossification and impedance.

**Figure 5.**
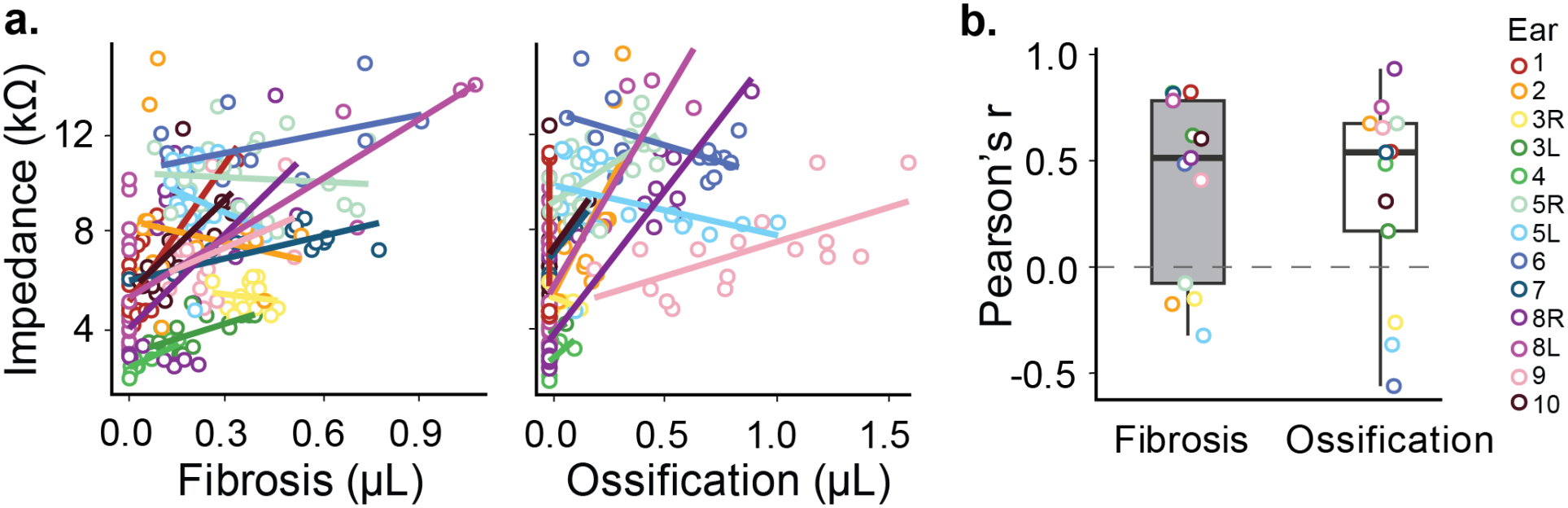
a: Raw impedance data as a function of fibrosis (left) and ossification (right). Individual ears distinguished by colors with best fit lines plotted. 5b: Pearson correlation coefficient from individual fits in 5a.

**Table 1:** Donor demographic table. Abbreviations: SNHL, sensorineural hearing loss; L, Left; R, Right; F, Female; M, Male; AB, Advanced Bionics; ERW, Extended Round Window; CO, Cochleostomy; SV, Scala Vestibuli; ST, Scala Tympani; CNC, Consonant-Nucleus-Consonant word recognition score; N.A, not available

| **Ear** | **Side** | **Sex** | **SNHL Etiology** | **Manufacturer** | **Electrode Array** | **Electrode Array Type** | **Insertion Approach** | **Insertion Location** | **Duration of Implant. (Months)** | **CNC Score (%)<sup>a</sup>** |
|---|---|---|---|---|---|---|---|---|---|---|
| 2 | L | F | Unknown | AB | Clarion CII | Lateral wall | ERW | ST | 101 | 44 |
| 6 | L | F | DFNA9 | AB | 1J | Lateral wall | CO | ST | 190 | N.A |
| 7 | L | F | Unknown | AB | 1J | Lateral wall | ERW | ST | 113 | N.A |
| 1 | L | M | Unknown | Cochlear | CI24R(CS) | Perimodiolar | ERW | ST | 83 | N.A |
| 3 | R | M | Cogan's Syndrome | AB | Helix | Perimodiolar | ERW | ST | 19 | 60 |
| 3 | L | M | Cogan's Syndrome | AB | Helix | Perimodiolar | ERW | ST | 19 | 50 |
| 4 | L | F | Meniere’s Disease | AB | Helix | Perimodiolar | ERW | ST | 131 | 44 |
| 5 | R | F | DFNA9 | Cochlear | CI24RE(CA) | Perimodiolar | ERW | SV | 129 | 10 |
| 5 | L | F | DFNA9 | Cochlear | CI24RE(CA) | Perimodiolar | ERW | SV | 81 | 20 |
| 8 | R | F | Meniere's Disease | Cochlear | CI24RE(CA) | Perimodiolar | CO | ST | 197 | N.A |
| 8 | L | F | Meniere's Disease | Cochlear | CI24RE(CA) | Perimodiolar | CO | SV | 169 | N.A |
| 9 | R | M | Unknown | AB | Helix | Perimodiolar | ERW | ST | 215 | N.A |
| 10 | L | M | DFNA9 | AB | Mid-Scala | Perimodiolar | CO | ST | 67 | 12 |

**Table 2:**
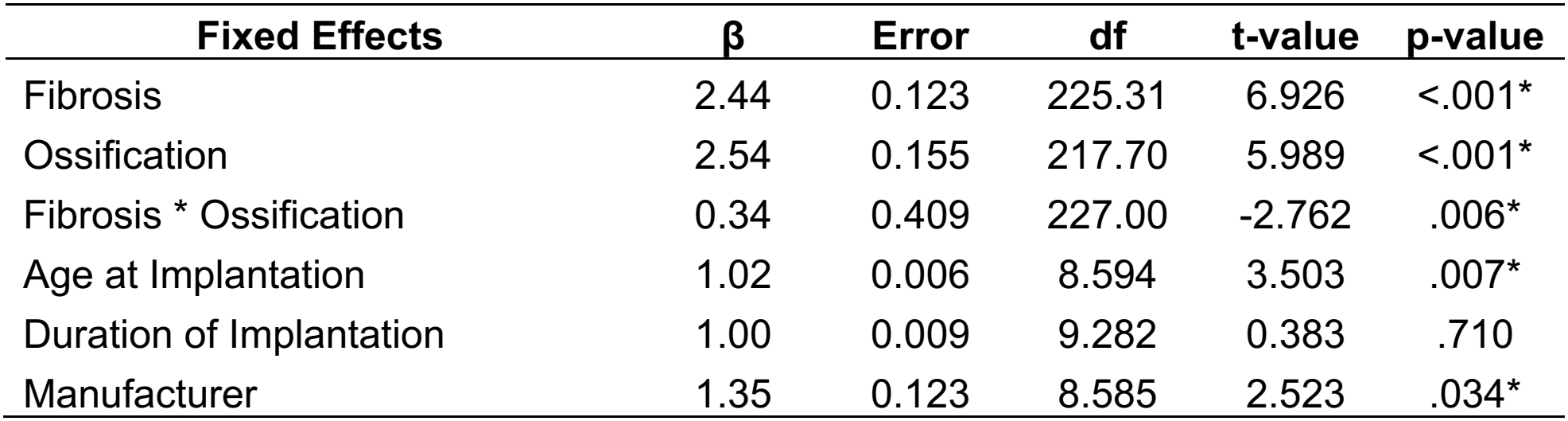
Results of the mixed effect model. Significant p-values (i.e., p < .05) are identified with an asterisk. Coefficients are back-transformed. Manufacturer statistics were represented as Cochlear Americas referenced to Advanced Bionics.

| **Fixed Effects** | **β** | **Error** | **df** | **t-value** | **p-value** |
|---|---|---|---|---|---|
| Fibrosis | 2.44 | 0.123 | 225.31 | 6.926 | <.001* |
| Ossification | 2.54 | 0.155 | 217.70 | 5.989 | <.001* |
| Fibrosis * Ossification | 0.34 | 0.409 | 227.00 | -2.762 | .006* |
| Age at Implantation | 1.02 | 0.006 | 8.594 | 3.503 | .007* |
| Duration of Implantation | 1.00 | 0.009 | 9.282 | 0.383 | .710 |
| Manufacturer | 1.35 | 0.123 | 8.585 | 2.523 | .034* |

The interaction between fibrosis and ossification on impedance was also significant (log-transformed β = -1.12, back-transformed β = 0.34, p = .003) and indicated that the rate at which impedance was affected by one of the variables depended on the amount present of the other variable. For example, at low levels of fibrosis, there is a predicted steep rise in impedance as ossification increases (Figure 6). However, when fibrosis levels are high, the rise in impedance as ossification increases is more gradual. In other words, the effect of ossification on impedance is strongest when fibrosis is low or not present. The same pattern is observed with fibrosis. In addition to the main study effects, we also observed a significant effect of age at implantation (log-transformed β = 0.02, back-transformed β = 1.02, p = .007), such that older age at implantation was associated with higher impedance.

**Figure 6:**
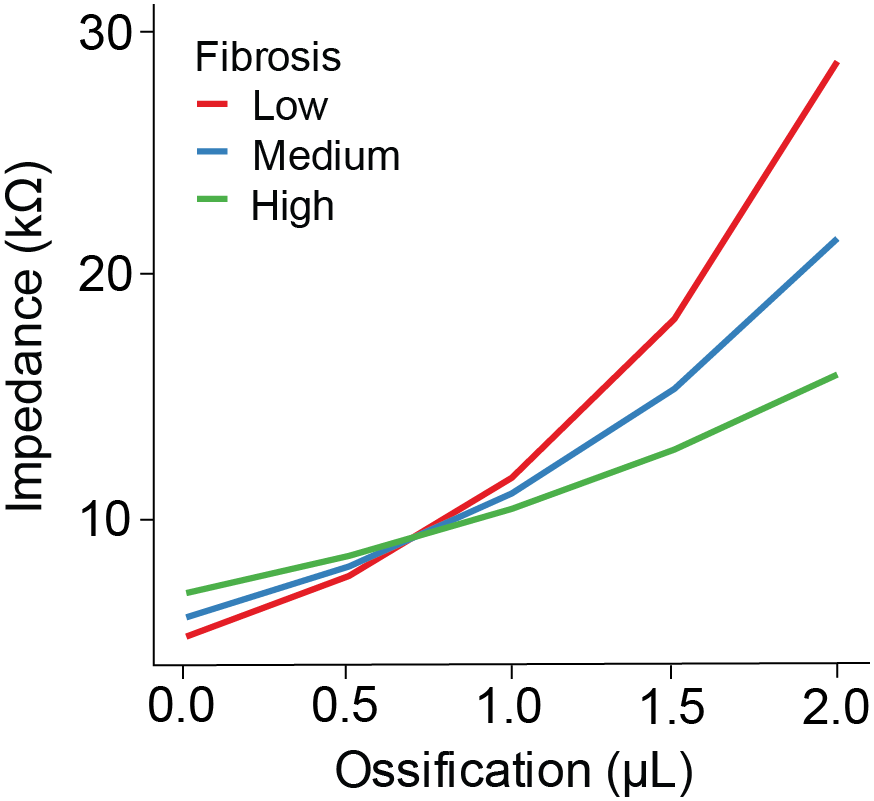
Interaction effect between fibrosis and ossification on impedance. Predicted impedance values from the mixed effect model plotted as a function of ossification categorized by fibrosis level.

## Discussion

To the authors’ knowledge, this was the first study to quantify ossification and fibrosis around each electrode contact in humans with high granularity. This precise quantification allowed for the first time comparison of fibrosis and ossification to clinical impedance, measured at individual electrodes during life. We found a significant effect of fibrosis and ossification on clinical impedance such that increases in fibrosis and ossification were associated with heightened impedance. We also observed a significant interaction effect between fibrosis and ossification such that the effect of each variable on impedance was dependent on the level of the other variable. Aligning with prior literature (e.g., 3,14,28,29), we visually observed more ossification towards the base of the array, likely due to insertion trauma. It is important to note that we did not control for length of array or insertion depth in our analyses and the differences in distribution of fibrosis and ossification between the two manufacturers in Figure 4 are likely due to variability in these factors among the specimens.

### The Role of Fibrosis and Ossification on Impedance

The positive effect of fibrosis and ossification on impedance suggests that with increased fibrosis or ossification, increases in impedance are also observed. This result is supported by prior work in animal models that have found fibrosis and ossification related to impedance in cats (9,30), and guinea pigs (12). Interestingly, we found that the relative impact of ossification on impedance was dependent on the amount of fibrosis present (and vice versa). The interaction suggested that the effect of the individual variables on impedance was dampened if the presence of the other variable was high. At low levels, the effects seem to be additive on impedance, but at high levels, the effects are weakened. This can be interpreted by considering the physical space constraint in the cochlea. As space becomes limited, as in the case with high amounts of fibrosis/ossification, a ceiling effect is approached and there is less room for additional ossification/fibrosis to make a meaningful impact on impedance.

In the current framework, ossification and fibrosis are thought to affect impedance by contributing to the access resistance. It is possible however, that the fibrotic sheath that forms around the array also impacts the polarization impedance. Prior studies have postulated that when fibrous growth on the electrode surface that forms after implantation is not expelled upon electrical stimulation during CI activation, an increase in the capacitance of the electrode-electrolyte interface may occur, which would increase the polarization impedance (9,31–33). To support our conceptual framework, we would need to comprehensively separate access resistance and polarization impedance from the total impedance. Although modern approaches and modeling techniques allow for the decomposition of total impedance (e.g., 16,33,34), it is not possible to assess these aspects of impedance retrospectively. In light of this limitation, there is compelling evidence from the literature that access resistance dominates the total impedance measure after the initial few months post-activation (12,16,30,33). Because we are using the last measured impedance before death, it is likely that the impedance measures are highly reflective of the access resistance (disregarding the donors with Advanced Bionics in which the clinical impedance = access resistance). Thus, our conceptual framework still holds in that fibrosis and ossification likely affect the access resistance component of clinical impedance.

### Effects of Age and Duration of Implantation on Impedance

In the current study, we found a significant effect of age at implantation, but not duration of implantation, on impedance such that later age at implantation was associated with higher impedance. This finding aligns with prior work that has found higher impedance associated with older age at implantation in adults (35). Interestingly however, this relationship does not seem to be reflected across the lifespan as there is evidence that pediatric groups show higher impedance relative to adults (36–38). The current study did not include any pediatric temporal bones to assess approximately when the relationship between impedance and age changes. It could be that age affects new tissue growth and thus impacts impedance as a result. However, the findings to support this theory are mixed. Some studies have found that age at implantation and duration of implantation do not correlate with new tissue growth (3,5,6,29), whereas other findings have linked duration of implantation to ossification but not fibrosis (2). The current study did not assess the relationship between age at implantation/ duration of implantation and fibrosis/ossification. Thus, it is unclear whether our age-related effects on impedance were mediated by the fibrosis and ossification responses.

### Manufacturer Differences in Impedance

For CIs, access resistance consists of elements of the electrode-tissue interface that impede current flow between the intracochlear electrodes and the extracochlear ground, namely the electrodes themselves, the lead wire, as well as the surrounding perilymph and bulky tissue (16,27). Polarization impedance reflects the electrode-electrolyte interface within the thin layer on the electrode surface and consists of a capacitive, charge-storing component and a faradic resistive component (16,39). In short, these variables characterize the electron transfer of the positively charged perilymph within the scala and the negatively charged electrodes (16,39).

The manufacturers used in this study have different ways to capture these resistivities. As in Figure 3, Advanced Bionics fitting software— either TargetCI or SoundWave—collects impedance in monopolar (MP) configuration (27). In Cochlear fitting software—Custom Sound—impedance can be measured in four different modes: common ground, MP1, MP2, and MP 1+2 (40). What differs between these modes is the order in which the intracochlear and extracochlear electrodes are stimulated. Common ground mode measures the impedances at the intracochlear electrodes. In the three MP modes, the intracochlear electrodes are the active electrodes while the extracochlear electrode—either the extracochlear lead or the case electrode (Figure 3)—is used as the ground electrode (41,42). The MP1 and MP2 configurations stimulate the 22 intracochlear electrodes, with the lead as the ground electrode in MP1 and the case as the ground in MP2. MP1+2 combines these approaches while intentionally shorting an active intracochlear contact to the lead and case returns (41). MP1+2 is the standard mode used in Cochlear devices and thus has been used in this experiment for comparison to Advanced Bionics impedance data (42). The most important detail that differs between the manufacturers is the components that make up the clinical impedance used in the study. Advanced Bionics clinical impedance data includes only access resistance whereas Cochlear clinical impedance data is a summation of access and polarization impedance. Another difference between the manufacturers is the size of the surface area of the electrode contacts. Cochlear Americas electrode contacts are smaller, relative to Advanced Bionics and smaller surface areas have been shown to relate to higher impedance (43). Thus, it is not surprising that we observed a significant effect of manufacturer on impedance data.

### Surgical & Audiological Implications

While higher impedance can affect device functionality and integrity, there are other perceptual consequences that have been related to fibrosis and ossification. Kawano and colleagues (44) found that threshold levels and dynamic range (measured during life) were negatively correlated with post-mortem ossification and fibrosis (quantified using a 0.3-0.4mm window centered at electrode contacts determined via x-ray imaging). The effects of fibrosis and ossification on auditory performance are mixed. One group found poorer word recognition related to total ossification within the cochlea, but not fibrosis, (6) while another group found no correlation between word recognition and these foreign body responses (5). Further, findings from our group suggest that fibrosis and ossification may be associated with post-implantation hearing loss (45). Thus, evidence from our study and others support the need for surgical and audiological interventions to reduce the risk of fibrosis and ossification and monitor impedance levels, respectively.

Modern “soft” surgical techniques have evolved over the past few decades to minimize insertion trauma and preserve residual hearing (46,47). Pharmacological approaches have also evolved to reduce inflammation and fibrous tissue around the implanted array (e.g., 12,22). Studies have attempted to categorize the benefit of steroid applications prior to and during surgery by measuring changes in impedance, but the findings are mixed. Based on a recent systematic review of human cochlear implant recipients, local delivery of steroids appears to be the most effective application for lowering impedance (22). However, the timescale of the postoperative benefit is variable, with most effects diminished by the 6-month mark (48–51). Further, some studies measured impedance prior to activation (52–54), which would impact the contribution of the polarization impedance and make it challenging to interpret whether changes in impedance were from the steroids acting on the new tissue (i.e., access resistance) or the electrode-electrolyte interface (i.e., polarization impedance). Moreover, some studies found no difference in impedance with steroid application in any of their measured time points (55–57). Thus, despite the promising benefit of steroid application with cochlear implantation, more comprehensive studies are necessary to fully understand their long term effects.

In addition to surgical intervention, improvements in audiological tools have also aided in interpreting the subcomponents of impedance. These methods use a combination of clinical and research tools as well as modeling to decompose impedance into access and polarization components. For example, electrochemical impedance spectroscopy has been used in animal models and human cadaveric specimens to separate impedance components both in-vivo and ex-vivo (8,58–61). Another method involves measuring voltage at multiple time points and reconstructing the waveforms to fit an electrical model of impedance in order to separate access and polarization components (13,16,30,62). Custom diagnostic tools and advances in clinical software to record impedance between electrode contacts across the array (i.e., electrode voltage telemetry-EVT/ transimpedance matrix – TIM/ electrical field imaging – EFI/ impedance field telemetry-IFT) have allowed researchers to explore various audiological and surgical outcomes within the context of access and polarization impedance (16,33,34,39,63). For example, Zarowski and colleagues (64) found that polarization resistance relates to comfort levels, which could aid audiologists in programming the implant. Transimpedance measures collected intraoperatively show promise in helping surgeons estimate insertion depth and positioning of the implant (1,65). Unlike traditional clinical impedance which measures the resistance of current at a single electrode, transimpedance offers a way to capture the spread of the current across the array, which is highly valuable in translating to clinical outcomes. While not routinely used clinically, these advanced metrics of measuring impedance allow for a more comprehensive understanding of the individual electrophysiological properties that contribute to the resistance of current.

### Limitations and Future Directions

One limitation of the current study is the timeline of foreign body responses with respect to the measured clinical impedance. We used the last measured impedance before death to be as comparable to the histological assessment of the temporal bones. The average interval between death and the last measured impedance was 2.5 years (ranging between 0.34-8.88 years). However, it is thought that the foreign body responses occurred closer to the date of implantation, as prior studies have observed these responses in animal models to occur as early as a few days after implantation (66). Using impedance values closer to the date of implantation would likely reflect the true nature of these relationships; however, there is no way to confirm the timeline of these foreign body responses. Another limitation of the study is the inability to extract access resistance data from the impedance data of the donors with Cochlear Americas devices. This limitation put slight constraints on how we can interpret the effects of fibrosis and ossification on impedance. It is assumed that these responses are contributing mainly to the access resistance; however, without being able to separate access and polarization impedance from the total impedance calculation retrospectively, we are unable to support these assumptions with certainty. Finally, there are several factors that may impact the growth of fibrosis and ossification that were not accounted for in the analyses due to the power restrictions of our sample size. These include insertion techniques (2), length/type of electrode array (2), and history of intraoperative bleeding.

Future work in the new era of modern surgical and stimulation techniques could investigate the role of fibrosis and ossification in transimpedance and focused stimulation, as these methods may be impacted by the intracochlear environment between electrodes. Fibrosis and ossification will also be relevant for optimizing future iterations of computational models of the electrode-neuron interface (i.e., 67), which describes the effectiveness of the current at reaching the auditory nerve. With limited visualization technology, incorporating histopathology from temporal bone specimens into computational models is an important step in understanding how the cochlear environment impacts the effectiveness of the CI in living listeners.

## Conclusions

This study used a unique approach to precisely quantify fibrosis and ossification around each electrode contact to compare to clinical impedance measured during life in human cochlear implant users. Most of the fibrosis and ossification was localized to basal regions and we found that the amount of fibrosis and ossification around each contact was related to impedance. These results confirm theoretical, animal, and tissue-engineered models that suggest a relationship between these foreign body responses and impedance with high fidelity using human tissue. Due to the across-specimen and donor variability and power constrictions of our sample size, we cannot specify an amount of change in impedance that would be reflective of a specific amount of new tissue growth.

## Acknowledgement

The authors acknowledge and thank all of the donors who provided their temporal bones through the NIDCD National Temporal Bone Registry. The authors thank Jennifer T. O’Malley, MengYu Zhu, and Anbuselvan Dharmarajan for their help in processing histological specimens as well as David Perkel for discussions and feedback on the interpretations of results.

## Statement of Ethics

The procedures in the current study were conducted in accordance with the Declaration of Helsinki. All specimens were collected by the NIDCD National Temporal Bone Registry, Otopathology Laboratory at Massachusetts Eye and Ear Infirmary. The collection and investigation of specimens and donor clinical records was reviewed and approved by The Institutional Review Board (IRB) of Mass. General Brigham (2021P001593). Informed and written consent was received during life of all donated specimens.

## Conflict of Interest Statement

The authors state no conflicts of interest.

## Funding Sources

This work was supported NIH/NIDCD grants: U24 DC020849-04(AMQ) and R01DC021606-01 (JGA & AMQ).

## Author Contributions

NET: Conducted main scientific contributions including project design, analyses, figure generation, writing, and final review

AH: Assisted with analyses and writing

HW: Developed and helped implement Amira software for the analyses of fibrosis and ossification

CM: Gathered clinical records and assisted with writing AG: Assisted with analyses

JGA & AMQ: Senior authors equally contributed in overseeing the project, providing intellectual contributions including data interpretations and writing

## Data Availability Statement

Data used in the final analyses of this manuscript has been uploaded as supplemental information.

## Notes

### Competing Interest Statement

The authors have declared no competing interest.

### Author Declarations

IRB of Mass. General Brigham gave ethical approval for this work

